# Discovery and evaluation of diagnostic and prognostic biomarkers in D178N prion disease

**DOI:** 10.64898/2026.12.17.26370570

**Authors:** Jeannine A Frei, Margaret N Kelemen, Vanessa Laversenne, Meredith A Mortberg, Jennifer Myskiw, Brian Erickson, Craig Braun, Ryan Kunz, Alison Erickson, Sophia D’Alessandro, Kelli Devitte-McKee, Keisi Kotobelli, Kathleen Glisic, Alison J McManus, Christiane Stehmann, Steven E Arnold, Stephanie Booth, Brian S Appleby, Eric Vallabh Minikel, Sonia M Vallabh

**Author notes:** Correspondence to: Eric Minikel, 415 Main St Cambridge, MA 02140, USA. Conflict of Interest Statement BE, CB, RK, and AE are employees of IQ Proteomics.vSEA is an employee of The General Hospital Corporation (Massachusetts General Hospital) and acknowledges funding from Abbvie, AC Immune, Alzheimer’s Association, Athira, Challenger Foundation, Novartis, Seer Biosciences, Venture Wall, Chromadex, Ionis Pharmaceuticals, Janessen Pharmaceuticals, John Sperling Foundation, Gatehouse Bio, Eli Lilly/Fortrea, and Superfluid Dx; consulting fees from Allyx Therapeutics, BioVie, Bob’s Last Marathon, and Merck; and payment for expert testimony from Foster & Eldredge and ProSelect Insurance Co. BSA acknowledges research funding from Ionis; consulting fees from Ionis, Sangamo, and Gate Bio; and royalties from Wolters Kluwer. EVM acknowledges speaking fees from Abbvie, Eli Lilly, Vertex, and Voyager; consulting fees from Alnylam, Arrowhead, Deerfield, and Regeneron; and research support from Cenos, Eli Lilly, Gate Bio, Ionis, Regeneron, and Sangamo Therapeutics. SMV acknowledges speaking fees from Abbvie, Biogen, Eli Lilly, Illumina, Ultragenyx, and Voyager; consulting fees from Alnylam, Invitae, and Regeneron; and research support from Cenos, Eli Lilly, Gate Bio, Ionis, Regeneron, and Sangamo Therapeutics. The other authors report no other relevant disclosures.

## Abstract

Prion disease is often diagnosed using real-time quaking-induced conversion (RT-QuIC) but this is most sensitive in typical sporadic Creutzfeldt-Jakob disease and in E200K genetic prion disease. In atypical subtypes of prion disease including D178N genetic prion disease, RT-QuIC sensitivity is much lower, and it is currently impossible to predict proximity to onset of illness in at-risk carriers, which poses challenges for clinical trial enrollment. We analyzed CSF from 32 symptomatic D178N individuals, 32 matched non-prion rapidly progressive dementia (npRPD) controls, 8 asymptomatic at-risk D178N individuals, and 21 healthy normal volunteers. Using tandem mass tags (TMT) proteomics we quantified 1,799 proteins. Known biomarkers neurofilament light (NfL) and UCHL1 were the top hits; no novel protein abundance markers were identified. NfL signal in symptomatic D178N prion disease was driven primarily by cis-129M individuals, while UCHL1 was driven primarily by cis-129V. Both markers showed little ability to discriminate prion disease from npRPD, but some utility in distinguishing symptomatic individuals from at-risk carriers or healthy controls. 2 asymptomatic D178N-129M individuals converted to active disease, with 1 showing a 134% increase in plasma NfL 0.4 years before onset, but no change in UCHL1. Deer mouse PrP endpoint quaking induced conversion (EP-QuIC) remained negative before onset in all at-risk carrier CSF samples. In this unbiased search, NfL was the best marker for D178N prion disease, but there remains a need to better understand its performance characteristics in this population.

## Introduction

Prion disease is a fatal, usually rapidly progressive, neurodegenerative condition caused by misfolding of the prion protein (PrP)^1^. Most cases are sporadic — arising spontaneously with no known trigger — but ∼15% are caused by gain-of-function protein coding variants in the *PRNP* gene^2^. PrP-lowering therapies slow, delay, or prevent disease in animal models^3–7^, and are beginning to be tested in humans (NCT06153966, NCT07444580, NCT07832370). Early intervention is likely to be critical in patients^8^, and current trials are focusing on symptomatic patients at early disease stages as well as on pre-symptomatic carriers of *PRNP* variants.

Historically, much of the symptomatic phase of prion disease has been wasted in diagnostic odyssey^9,10^, with diagnosis based on markers of neuronal damage or death, such as T-tau and 14-3-3, hallmarks of late disease. CSF real-time quaking-induced conversion (RT-QuIC), a seeded amplification assay, has transformed diagnosis of sporadic prion disease once prion disease is clinically suspected, offering earlier and virtually definitive antemortem diagnosis^11,12^. For individuals with *PRNP* E200K, the most common pathogenic genetic variant, positive CSF RT-QuIC may even signal oncoming disease a few years prior to symptom onset^13–15^. In atypical forms of prion disease, including the next 2 most common genetic variants, P102L and D178N, RT-QuIC is unfortunately far less sensitive^14,16,17^. Neurofilament light (NfL), a non-specific biomarker generally interpreted to represent neuronal damage across many neurological illnesses^18^, is also generally less elevated in atypical subtypes of prion disease than in typical sporadic CJD^16,19–21^. NfL may become modestly elevated a few months before onset of rapid forms of prion disease and perhaps two years before onset of slowly progressive forms^14^, but neither its absolute concentrations nor within-individual trajectories appear to reliably identify at-risk individuals whose disease onset is imminent^13^.

D178N prion disease poses a particular challenge, because it is rapid once first symptoms appear, with median survival just 1 year from symptom onset^22^, and yet no diagnostic tests are reliably positive in symptomatic D178N individuals. Plasma NfL becomes elevated, but mostly in more advanced disease stages^23^. Thalamic hypometabolism can be detected by FDG-PET^24^ but its diagnostic sensitivity and specificity have not yet been quantified. Early presenting symptoms can be diverse, and indeed, historically, D178N in cis with codon 129M has been classified as fatal familial insomnia (FFI) while with in cis with 129V it has been called genetic Creutzfeldt-Jakob Disease (CJD), though phenotypic overlap is now recognized and both haplotypes are best classified as genetic prion disease^25^. Presence of a pathogenic *PRNP* variant plus a neuropsychiatric syndrome, in the absence of an alternative diagnosis, is sufficient to meet diagnostic criteria for probable prion disease^26,27^, yet we have encountered several clinical scenarios, including in individuals screening for a clinical trial, where greater certainty was desired. Some D178N individuals present first with insomnia that could alternatively be explained by obstructive sleep apnea, stress, or other causes, or with self-identified subjective cognitive impairment lacking other clinical correlates. Determining whether such patients are genuinely in the throes of prion disease is critical for trial eligibility.

Here we set out to use unbiased proteomics approaches, combined with validation using ultra-sensitive immunoassays, to discover biomarkers for diagnosis of D178N prion disease in symptomatic individuals as well as prognosis in at-risk individuals. Comparison to the right diagnostic categories is critical in biomarker studies^28^. Reasoning that an ideal biomarker for D178N prion disease should distinguish both between symptomatic and asymptomatic individuals with this variant, and between prion disease and its mimetics, we chose to include 4 groups: symptomatic D178N individuals, non-prion rapidly progressive dementia (npRPD) cases, asymptomatic D178N carriers, and healthy normal volunteers. While a blood biomarker would ultimately be ideal, discovery in blood is rendered difficult by high abundance plasma proteins such as albumin and hemoglobin, combined with the very low abundance of many CNS-derived proteins. We therefore focused on CSF. We also applied a recently reported seeded amplification assay using a universal deer mouse substrate^29^.

## Results

We assembled a set of CSF samples from symptomatic D178N prion disease cases, age- and sex-matched non-prion rapidly progressive dementia (npRPD) cases referred to prion surveillance for testing, and both asymptomatic D178N carriers and healthy normal volunteers (HNV) from the OBSERVE study^13,30^ (Table 1). npRPD individuals were demographically very well matched. Asymptomatic D178N carriers averaged 10 years younger than symptomatic cases and 7 years younger than HNVs, a mismatch deemed unavoidable and accepted as a limitation, given the high penetrance and mid-life onset of D178N prion disease^22,31^.

**Table 1.** Cohort characteristics. *All asymptomatic carriers are D178N-129M. **Mean±SD; for OBSERVE participants, age represents the age at most recent study visit, and the single most recent available at the time (as of 2024) was used for proteomics analysis, while samples from all visits (2017-2025) were used in the immunoassay analyses. ***Mean±SD (range).

|  | **N** |  |  |  |  |  |  |
| **Group** | **Unique individuals** | **CSF samples (TMT)** | **CSF samples (immuno-assay)** | **CSF per individual (immuno-assay)\*\*\*** | **Sex** | **Age\*\*** | **Years** |
|---|---|---|---|---|---|---|---|
| Symptomatic D178N prion disease | 32 | 32 | 31 | 1 | 17M/15F | 50.1±8.1 | 2002-2022 |
| *D178N-129M* | 21 | 21 | 20 | 1 | 13M/8F | 49.8±9.3 | 2005-2020 |
| *D178N-129V* | 11 | 11 | 11 | 1 | 4M/7F | 50.8±5.4 | 2002-2022 |
| Non-prion rapidly progressive dementia (npRPD) | 32 | 32 | 31 | 1 | 17M/15F | 50.4±8.3 | 2000-2023 |
| Asymptomatic D178N carrier* | 8 | 6 | 25 | 3.6±2.8 (1-8) | 3M/5F | 39.8±9.9 | 2017-2025 |
| Healthy normal volunteer (HNV) | 21 | 14 | 60 | 2.9±2.0 (1-9) | 6M/15F | 46.8±13.3 | 2017-2025 |

Using tandem mass tags (TMT) proteomics we quantified proteins corresponding to 1,799 human gene symbols in these CSF samples (Table 1). For this discovery phase, 1 sample per asymptomatic carrier and HNV was utilized. Comparing symptomatic D178N cases to either HNVs (Figure 1A) or asymptomatic D178N carriers (Figure 1B) yielded many slightly decreased proteins but zero proteins with Bonferroni-significant increases in abundance (Figure 1A), though by magnitude of change, neurofilament light (NfL; *NEFL*) and medium (NfM; *NEFM*) were the #1 and #2 nominally significant hits for both comparisons (log2 fold change range 4.03 to 4.25). When compared with npRPD (Figure 1C), symptomatic D178N cases exhibited only very slightly numerically elevated neurofilaments, not even reaching nominal significance, while the #1 hit was UCHL1/PGP9.5 (*UCHL1*; log2 fold change +1.59, Bonferroni P = 0.019). When symptomatic D178N were compared to all 3 other groups in combination (Figure 1D), *UCHL1* remained the top hit (log2 fold change +1.63, Bonferroni P = 2.7e-5). By TMT, NfL in symptomatic D178N averaged 19.0 times the HNV mean, widely overlapping the npRPD distribution which averaged 12.6 the HNV mean (Figure 1E). UCHL1 displayed a smaller effect size but cleaner separation, with symptomatic D178N averaging 3.2 times the HNV mean while npRPD averaged 1.1 times the HNV mean (Figure 1F). These results nominated both biomarkers for further characterization. We also specifically examined previously reported marker candidates total tau (T-tau; *MAPT*)^32–34^, alpha^35,36^ and beta^21^ synuclein (*SNCA* and *SNCB*), neuron-specific enolase^37^ (NSE, *ENO2*), and shadow of prion protein^38^ (Shadoo or Sho; *SPRN*), but none of these were top hits in the overall analysis (Figure 1D).

**Figure 1.**
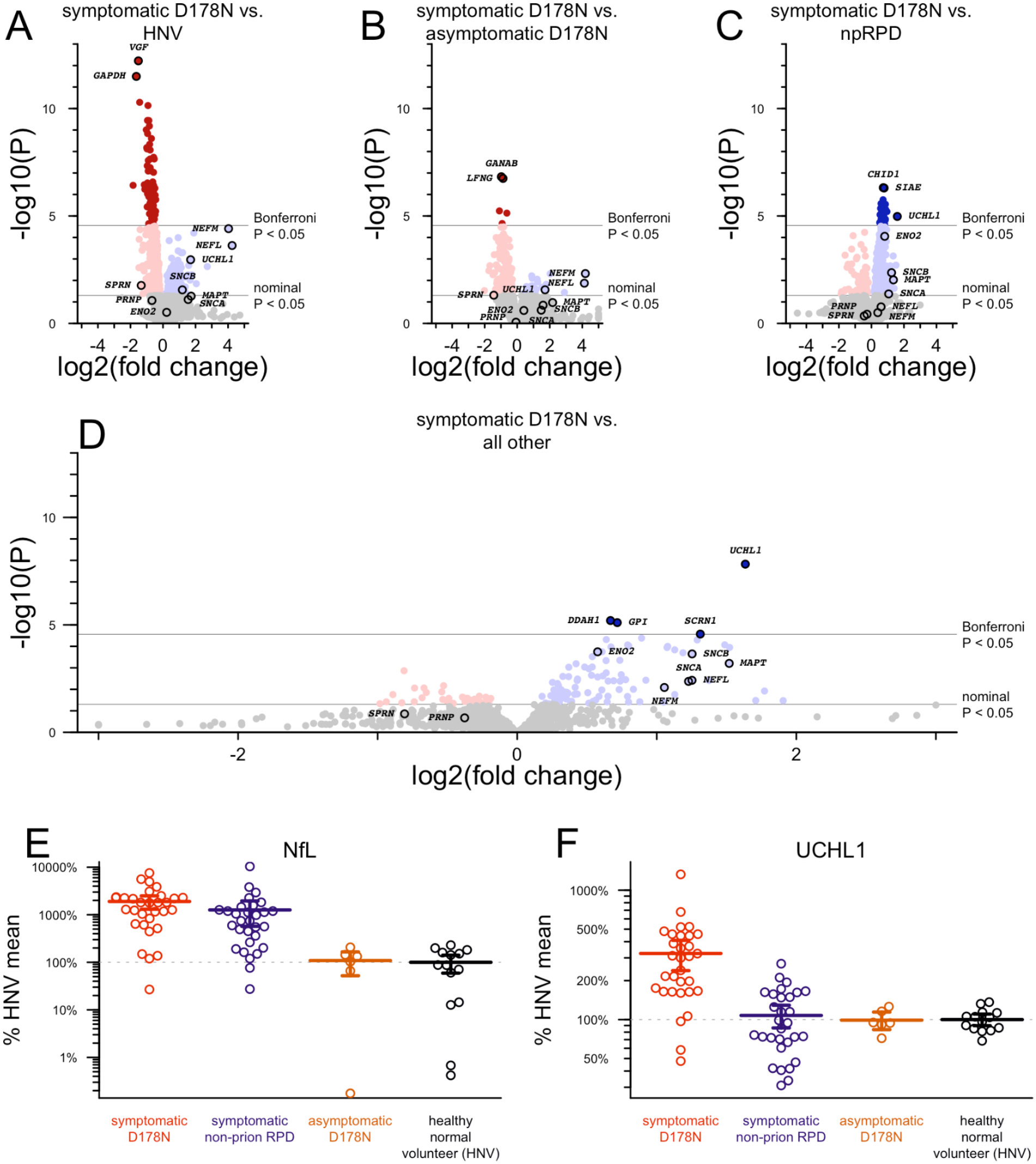
Proteomic discovery of candidate D178N prion disease biomarkers. A-D) Volcano plots of proteomic hits from comparing the diagnostic groups indicated at top of each plot. Each point is one gene. **E-F)** Protein abundance from TMT data for NfL (NEFL, **E**), and UCHL1 (**F**) normalized to the mean of healthy normal volunteers (HNV). Each point is one individual.

Among symptomatic D178N individuals with prion disease, comparison of TMT protein abundances for cis-129V individuals versus cis-129M individuals revealed no Bonferroni-significant hits (Figure 2A), but pointed to several potential differences in the behavior of known markers (Figure 2B-G). Elevation of neurofilaments (NfL and NfM) was more pronounced in cis-129M (Figure 2B-C), and PrP, which is known to be constitutively reduced in CSF, not only in symptomatic individuals but even in asymptomatic carriers^13,30^, was lower for cis-129M (Figure 2D). Conversely, UCHL1 (Figure 2E) and two 14-3-3 isoforms, epsilon (*YWHAE*) and eta (*YWHAH*; Figure 2F-G) were more elevated in cis-129V individuals.

**Figure 2.**
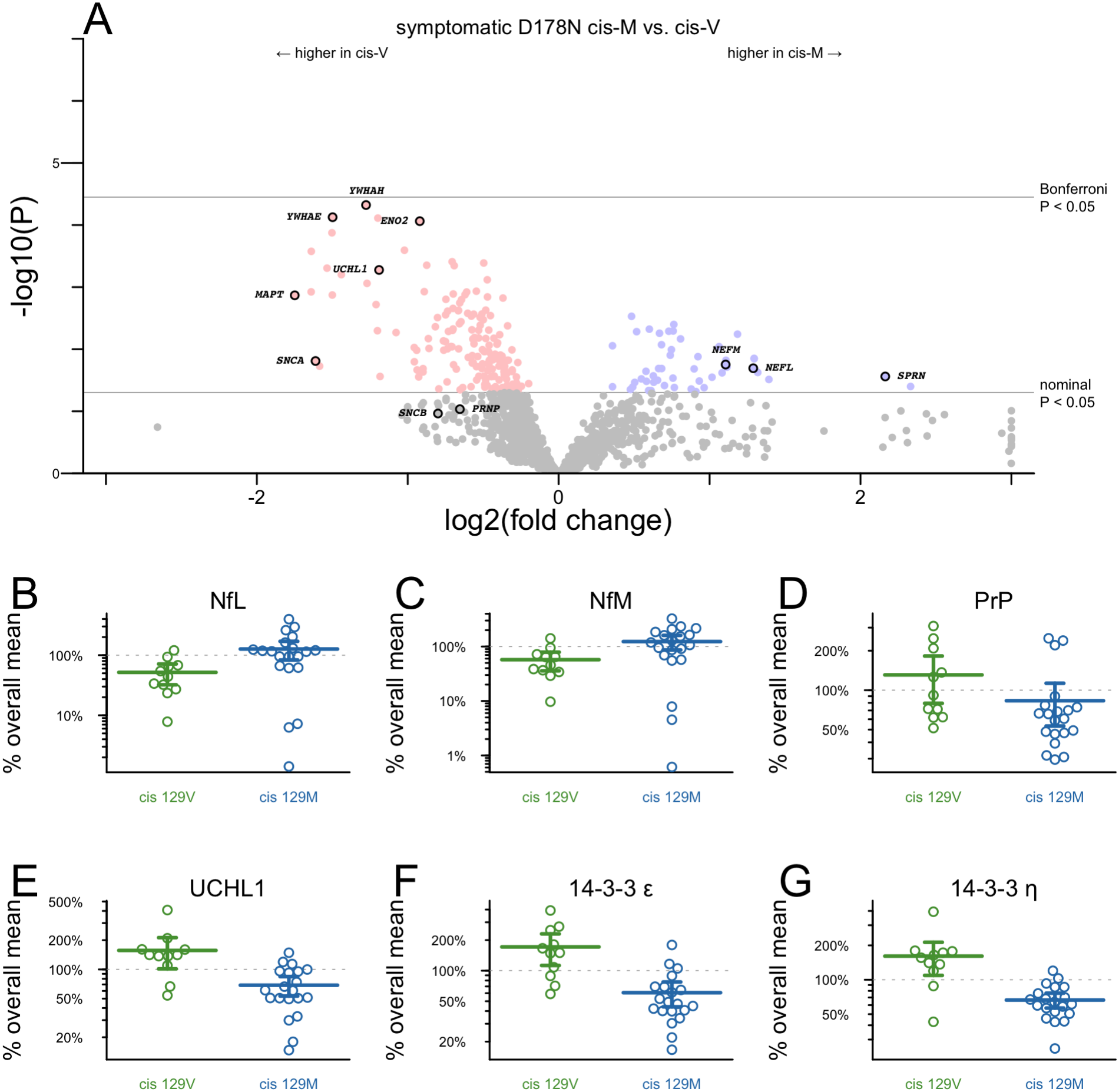
TMT comparison of symptomatic D178N individuals, cis-129M vs. cis-129V. **A)** Volcano plot of symptomatic D178N individuals, cis-129M vs. cis-129V. Each point is one gene. **B-G)** Individual protein beeswarm plots, normalized to the overall mean of symptomatic D178N individuals as 100%. Each point is one individual.

For further validation by immunoassay, we selected NfL and UCHL1 because kits are commercially available, and both markers have been previously characterized both in D178N prion disease^23,39^ and in sporadic CJD^14,16,19–21,39,40^. In the validation phase, all available CSF samples from serial study visits for each asymptomatic carrier and HNV were analyzed, together with all symptomatic D178N and npRPD CSF. UCHL1 measured by immunoassay (Figure 3A) reproduced the result from TMT, within an even larger fold difference versus healthy individuals (mean 5,422 pg/mL in symptomatic D178N vs. 827 pg/mL in healthy controls, 6.6-fold increase, P = 7.2e-11, Wilcoxon test) and asymptomatic D178N carriers (mean 671 pg/mL, 8.1-fold increase, P = 2.7e-8, Wilcoxon test. The difference versus npRPD (mean 3,518 pg/mL) was also significant (P = 4.2e-4) despite the npRPD average being raised by a single dramatic outlier (a sample that had failed TMT analysis). The UCHL1 signal proved to be driven predominantly by symptomatic D178N-129V individuals, who averaged 2.57-fold higher than D178N-129M (P = 6.3e-4, Figure 3B). UCHL1 had little utility for discriminating symptomatic D178N from npRPD (AUC = 0.76, Figure 3C) but modest utility for distinguishing from healthy individuals of either genotype (AUC = 0.93, Figure 3D). In serial CSF samples collected from non-converting OBSERVE participants, both asymptomatic D178N carriers and HNVs exhibited stable test-retest UCHL1 over time (mean CV=11.8%, Figure 3E) with no discernible upward trend over time. Of 2 D178N OBSERVE participants who converted to active disease, changes in CSF UCHL1 prior to onset (Figure 3F) were well within the range of changes observed in non-converters (Figure 3E).

**Figure 3.**
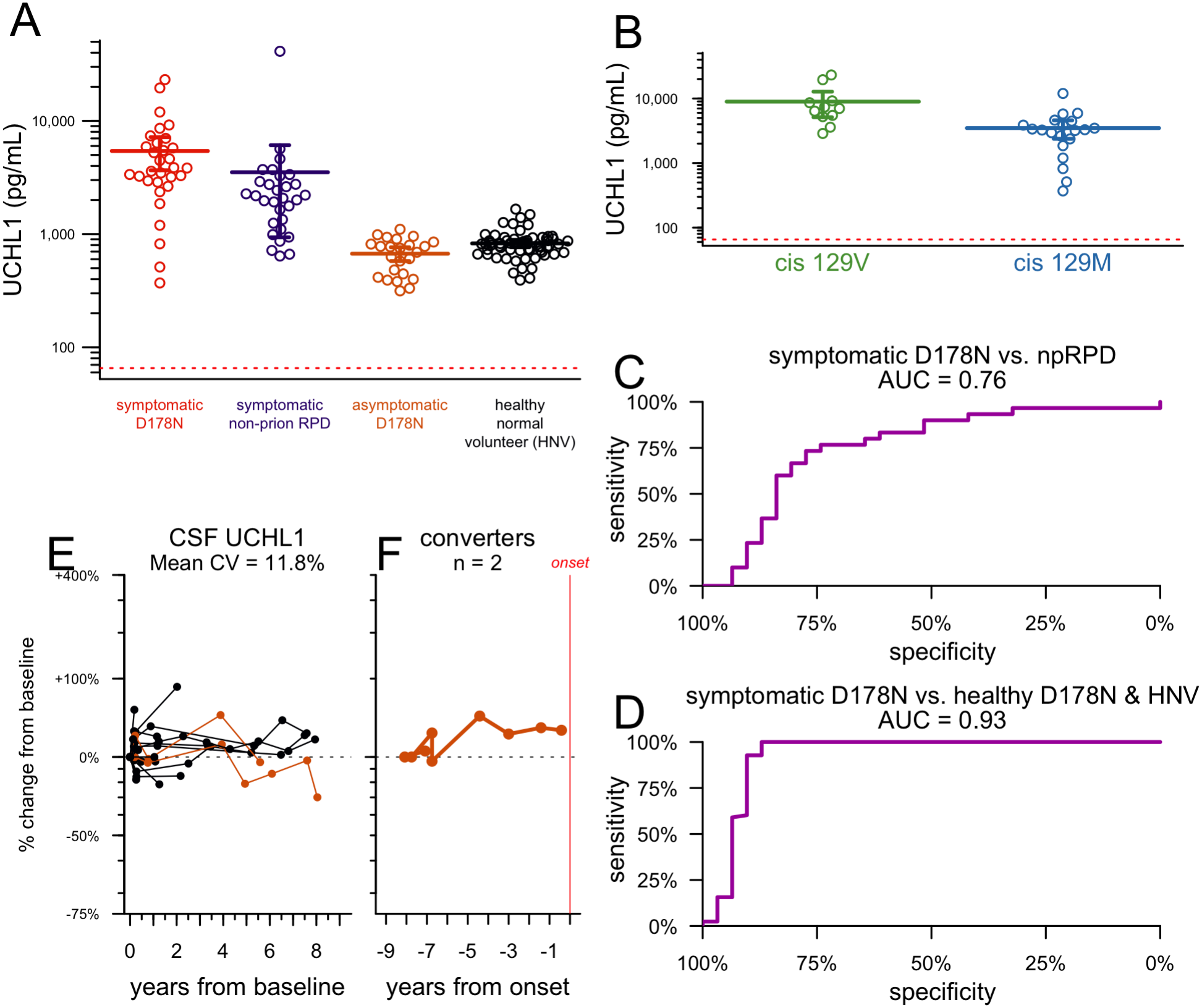
Validation of UCHL1 by ultrasensitive immunoassay. **A)** Beeswarm plot of UCHL1 measured by immunoassay. Each point is one CSF sample, where symptomatic D178N and npRPD individuals have just one sample each, HNV and asymptomatic D178N have multiple CSF samples each. **B)** Breakdown of the same symptomatic D178N data from panel (A) by cis codon 129. **C)** Receiver-operator characteristic curve for UCHL1 to classify symptomatic D178N vs. npRPD based on data from (A). **D)** Receiver-operator characteristic curve for UCHL1 to classify symptomatic D178N vs. asymptomatic D178N and HNV based on data from (A). **E)** Longitudinal CSF UCHL1 in non-converting asymptomatic D178N and HNV, normalized to each individual’s first CSF sample. **F)** Longitudinal CSF UCHL1 in 2 D178N converters, normalized to each individual’s first CSF sample.

NfL measured by immunoassay averaged higher in npRPD than in symptomatic D178N (Figure 4A), though both groups were far above the distribution in healthy individuals. Converse to UCHL1, the NfL elevation in symptomatic D178N was driven primarily by D178N-129M individuals, averaging 2.76-fold higher than D178N-129V (P = 1.6e-3, Figure 4B). As expected based on TMT results, NfL provided no power to discriminate symptomatic D178N from npRPD (AUC = 0.54, Figure 4C) but modest discrimination versus healthy individuals (AUC = 0.91, Figure 4D). We evaluated longitudinal CSF and plasma NfL in OBSERVE participants (Figure 4E-H). NfL is correlated with age, reportedly rising 3.3% per year of life even in healthy controls^18^; we likewise observed an upward trend over time (4.0% per year in CSF, 3.3% in plasma) among non-converting carrier and HNV OBSERVE participants, with this age-related increase perhaps contributing somewhat both to overall variability (mean CV = 9.5% in CSF and 18.9% in plasma, Figure 4E and 4G) and to longitudinal changes in converters (Figure 4F and 4H). In the 1 converter with no recent samples prior to onset, the increase in CSF NfL, while large relative to natural variability (Figure 4E), is unlikely to be reflective of any true neuronal damage signal, because it occurs too early — 7.1 years before onset — and is contradicted by a drop in plasma NfL (Figure 4F and 4H). In contrast, the converter followed up to 0.4 years before onset showed a +143% increase in CSF NfL (from 571 to 1,385 pg/mL, Figure 4F) and +134% in plasma NfL (from 8.8 to 20.6 pg/mL, Figure 4H). Based on age alone, using the 4.0% and 3.3% year-on-year increases fit from the non-converters and controls, we would have expected increases of only 33% in CSF and 27% in plasma in this individual.

**Figure 4.**
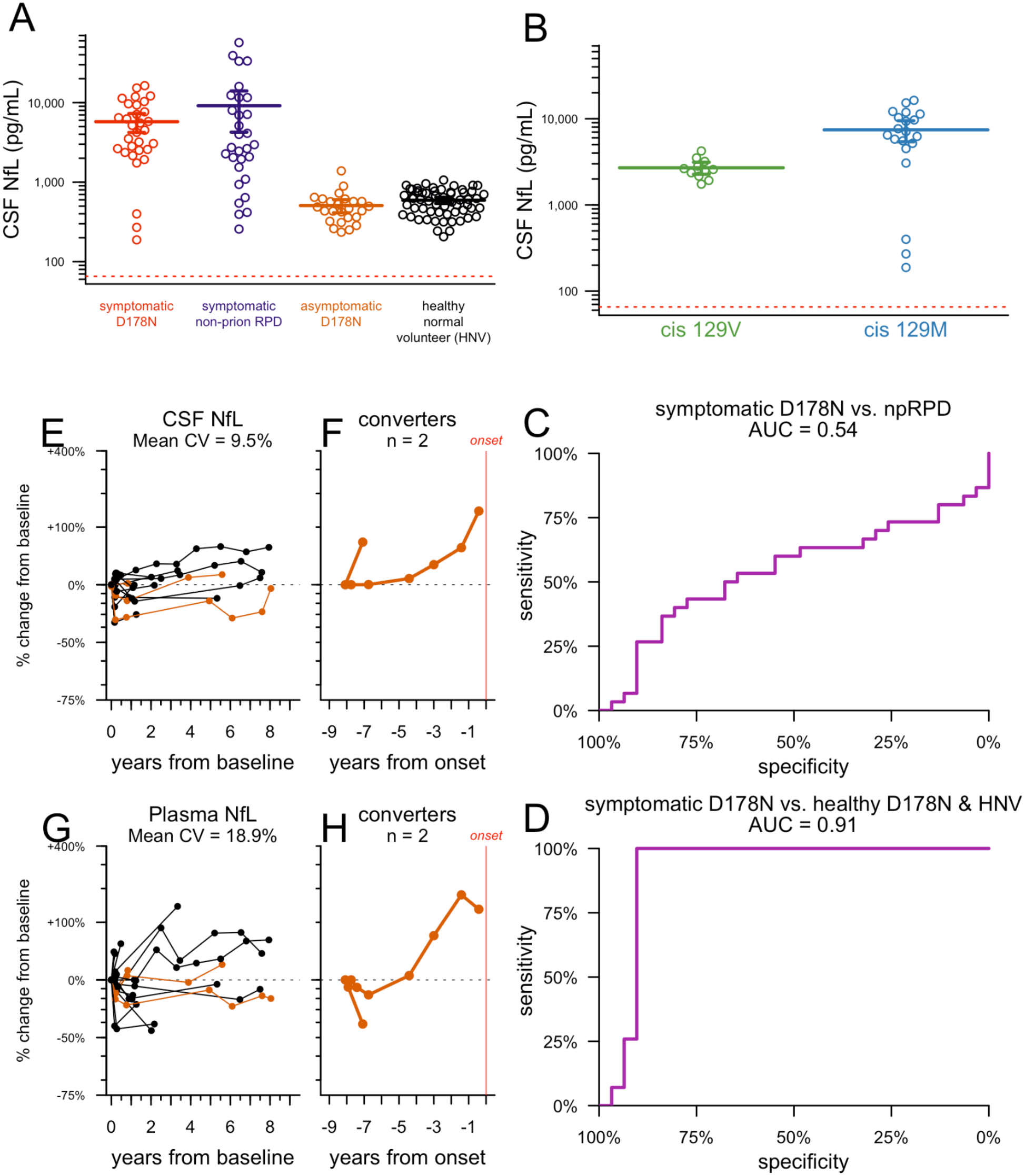
Validation of NfL by ultrasensitive immunoassay. **A)** Beeswarm plot of NfL measured by immunoassay. Each point is one CSF sample, where symptomatic D178N and npRPD individuals have just one sample each, HNV and asymptomatic D178N have multiple CSF samples each. **B)** Breakdown of the same symptomatic D178N data from panel (A) by cis codon 129. **C)** Receiver-operator characteristic curve for NfL to classify symptomatic D178N vs. npRPD based on data from (A). **D)** Receiver-operator characteristic curve for NfL to classify symptomatic D178N vs. asymptomatic D178N and HNV based on data from (A). **E)** Longitudinal CSF NfL in non-converting asymptomatic D178N and HNV, normalized to each individual’s first CSF sample. **F)** Longitudinal CSF NfL in 2 D178N converters, normalized to each individual’s first CSF sample. **G)** Longitudinal plasma NfL in non-converting asymptomatic D178N and HNV, normalized to each individual’s first plasma sample. **H)** Longitudinal plasma NfL in 2 D178N converters, normalized to each individual’s first plasma sample.

Finally, we tested all samples using a recently reported EP-QuIC protocol leveraging deer mouse PrP as a universal substrate for prion detection^29^. When the assay was implemented at the Broad Institute with 15 µL CSF seeding, the best sensitivity/specificity tradeoff was obtained at 42 hours (Table 2) rather than 48 h or the 66 h previously determined to be optimal (Table S1-S2), with significant spontaneous fibril formation at 66 hours. 9/10 positive control (sCJD and E200K) CSF samples were positive, providing a sensitivity of 90% (95%CI, 60-98%). 13/31 symptomatic D178N samples were positive, for a sensitivity of 42%. Sensitivity was higher in D178N-129V (9/11, 82%) than in D178N-129M (4/20, 20%). There were no obvious impacts of the trans codon 129 allele (Table S1). Of the symptomatic D178N CSFs tested in this assay, 13 had been tested by conventional RT-QuIC^41^ in the U.S. surveillance center diagnostic pipeline, of which only 1 was positive (Table S1). Pre-analytical variables likely contributed to the lower sensitivity than that previously reported^29^ (see Discussion). No EP-QuIC positives were observed in npRPD, HNV, nor in asymptomatic D178N carriers. The negatives (and 1 indeterminate) for the asymptomatic D178N carriers encompassed all converter CSFs, including the sample taken 0.4 years before onset.

**Table 2.** Sensitivity of deer mouse PrP EP-QuIC across diagnostic groups. Based on 4-fold relative fluorescence increase at 42 hours in technical triplicate with 15 µL CSF specimen. We called 2/3 or 3/3 technical replicates as positive, 1/3 indeterminate, and 0/3 negative. 4 samples had sufficient CSF volume for just 2 technical replicates: 1 symptomatic D178N-129V sample was called positive based on 2/2 replicates, while 1 symptomatic D178N-129M, 1 asymptomatic D178N carrier, and 1 npRPD were each called negative based on 0/2.

| **Group** | **Positive** | **Indeter-minate** | **Negative** | **Total** | **Sensitivity** |
|---|---|---|---|---|---|
| Symptomatic D178N prion disease | 13 | 6 | 12 | 31 | 42% (26%-59%) |
| *D178N-129M* | *4* | *4* | *12* | *20* | *20% (8%-42%)* |
| *D178N-129V* | *9* | *2* | *0* | *11* | *82% (52%-95%)* |
| Non-prion rapidly progressive dementia (npRPD) | 0 | 3 | 16 | 19 | 0% (0%-17%) |
| Asymptomatic D178N carrier* | 0 | 1 | 24 | 25 | 0% (0%-13%) |
| Healthy normal volunteer (HNV) | 0 | 1 | 12 | 13 | 0% (0%-23%) |
| Positive controls (sCJD & symptomatic E200K) | 9 | 1 | 0 | 10 | 90% (60%-98%) |

## Discussion

Unbiased proteomic analysis of CSF identified two previously reported markers, NfL and UCHL1, as the top biomarkers for symptomatic D178N prion disease. Our data replicate previous reports of these markers^23,39^ in this rare disease subtype, provide reinforced estimates of sensitivity and specificity, and illuminate biomarker differences between the D178N cis-129M and cis-129V haplotypes. At the same time, despite an unbiased approach with 1,799 proteins quantified, we were unable to identify any new or superior markers. Alternative proteomic approaches such as data-independent acquisition (DIA) might be able to quantify more proteins, and improve power by minimizing batch effects. Nonetheless, any new insights from such approaches are likely to be limited to less abundant proteins and/or smaller effect sizes, both of which are more difficult starting points for assay optimization.

Detecting prion seeds in CSF in atypical prion disease subtypes has long been a challenge. This challenge may stem from substrate incompatibility, inspiring the development of more universal substrates, and/or from lower concentrations of seeds per unit volume of CSF^42^, correlating to lesser PrP^Sc^ deposition in the brain in these subtypes. The landmark work of Myskiw et al^29^ established deer mouse PrP EP-QuIC as a powerful method to detect seeds in symptomatic D178N prion disease, with 92% sensitivity. Here, we demonstrate 82% sensitivity in D178N-129V cases, but we obtained relatively lower sensitivity overall (42%) and in D178N-129M specifically (20%). There are likely several factors that contributed to the lower sensitivity we were able to achieve. First, our samples are older: we used CSF from 2000 onward, while Myskiw et al used samples from 2016 onward. Second, ours suffered up to 4 freeze/thaw cycles as we performed different assays in serial. Reports differ as to whether cold storage time and freeze/thaw affect RT-QuIC seeding activity^43,44^. It is possible that the impact of these variables is minimal for CSF samples with relatively high seed concentrations, such as sCJD, but may be detrimental for low-seed CSF samples such as D178N. Third, our cohort is more seeding-negative: only 1/13 D178N CSFs tested here were positive by conventional RT-QuIC, versus 4/13 in the cohort of Myskiw et al. Fourth, for reasons not yet known, we observed widespread spontaneous seed formation at 66 hours in our laboratory. This was not a property of the particular substrate batch, which behaved well at 66 hours in the Booth laboratory. To restrict false positives, we analyzed our assay results at only 42 hours, but D178N-129M samples may exhibit slower seeding kinetics than other disease subtypes, and these slowly seeding samples may have been disproportionately classified as negative due to the earlier timepoint. Transferring seeding assays between laboratories is challenging, and results in our laboratory might be affected by ambient conditions such as temperature, humidity, and vibration.

Our data suggest that NfL has some prognostic utility in asymptomatic D178N carriers, with 1 converting individual showing a fold change compared to individual baseline that was well above age-adjusted expectation at 0.4 years before disease onset, in both CSF and plasma. Plasma, but less so CSF, NfL, was also elevated in this individual 1.4 years before onset. This is consistent with previous reports indicating that neurodegeneration markers become elevated only very shortly before onset in rapidly progressive forms of prion disease^13,14,45^. This suggests some prognostic utility for NfL in D178N carriers, though this must be weighed against the background of age-related change, natural fluctuations (plasma CV=18.9% in our cohort), and risk that factors other than neuronal damage could trigger spikes in NfL^46^. We did not observe a rise in UCHL1 before onset, but all of our asymptomatic D178N carriers are cis-129M, whereas our data show that UCHL1 has higher sensitivity in cis-129V individuals.

Our study has limitations. While our symptomatic D178N and npRPD individuals were demographically well-matched, our asymptomatic D178N carriers and healthy controls were younger. Over >8 years of follow-up, we observed only 2 asymptomatic D178N individuals convert to active disease, only 1 of whom had a recent CSF and plasma sample available. Our TMT proteomics approach was unbiased but did not exhaustively measure all proteins in CSF, and likely lost some statistical power after controlling for batch effects across 5 separate plexes. Our implementation of the EP-QuIC protocol was likely imperfect given that we observed different spontaneous amyloid formation kinetics than those previously reported, and the poor control of pre-analytical variables in our samples, particularly freeze/thaw cycles, likely reduced our sensitivity.

Validation of biomarkers for rare atypical subtypes of prion disease, particularly D178N, remains a priority for the field. Identifying additional onset-proximate D178N carriers and determining whether prodromal elevation of NfL and positivity of prion seeding can be detected are key future directions.

Our work has implications for clinical trials in both symptomatic and pre-symptomatic populations. In symptomatic clinical trials, when screening D178N individuals appearing to be in very early disease stages, NfL may be of some utility, but for now, clinical judgment and exclusion of other causes for reported symptoms will remain important for establishing trial eligibility. Regarding pre-symptomatic clinical trials, the difficulty, as demonstrated here, of confidently identifying onset-proximate individuals, rules out a prodrome-oriented secondary prevention approach^47^, and instead reinforces the need for a primary prevention approach, where individuals are included based on genotype alone, and treated to lower CSF PrP as a primary endpoint^48^.

## Methods

### Ethical approval

Use of symptomatic patient samples is covered by University Hospitals Cleveland Medical Center’s Institutional Review Board (IRB) protocol for deidentified data and specimens used in surveillance activities (01-14-18), by the Broad Institute’s Office of Human Subjects Research (NHSR-4943), and University of Melbourne Human Research Ethics Committee (HREC #34103). Use of pre-symptomatic and healthy volunteer samples from the OBSERVE study (NCT05124392) is covered by Mass General Brigham IRB (2017P000214). Study design and data analysis were a joint collaboration between Case Western Reserve University and Broad Institute researchers.

### Proteomics sample preparation

Sample preparation was performed in the prion laboratory utilizing previously reported best practices^49,50^ to abolish prion seeding activity in peptide preparations. CSF samples (400 µL) were depleted of abundant plasma proteins using High-Select Top14 Abundant Protein Midi Spin Columns (Pierce A36370). Depleted samples were brought to 2% (w/v) SDS, reduced with 20 mM tris(2-carboxyethyl)phosphine (TCEP; Bond-Breaker, Thermo Fisher, 77720) for 30 min at 37 °C, cooled to room temperature, and then alkylated with 15 mM iodoacetamide for 60 min in the dark. Excess iodoacetamide was quenched by adding TCEP to a final concentration of 40 mM. Protein was precipitated by methanol-chloroform precipitation, with 2 mL chloroform, 4 mL methanol, and 3 mL water added sequentially, vortexing after each addition, followed by centrifugation at 3,214 *g* for 10 min. The upper phase was removed and the protein pellet was washed thrice with 3-4 mL methanol again centrifuging at 3,214 *g* for 10 min after each wash. The final pellet was air-dried for 30 min, then resuspended in 10 µL of 8 M guanidine hydrochloride at 37°C for 30 min and diluted with 75 µL of 0.2 M EPPS (pH 8.1) and 75 µL of HPLC-grade water. Proteins were digested first with recombinant LysC (Promega, V1671; 1:50 enzyme:protein, w/w) overnight at room temperature, and then with sequencing-grade trypsin (Promega, V5113; 1:50 enzyme:protein, w/w) for 6 h at 37°C. Digests were stored at -80 °C and shipped on dry ice to IQ Proteomics (Cambridge, MA) for TMT labeling and mass spectrometric analysis.

### Proteomics labeling, fractionation, and data acquisition

Tandem mass tags (TMT) proteomics was performed by IQ Proteomics in the same manner previously described for human CSF^46^. Briefly: peptides were labeled with 18-plex tandem mass tag (TMTpro) reagents (Thermo Fisher Scientific; 120 µg per channel) for 2 h at 25°C. Labeling efficiency and loading ratios were confirmed by pooling samples, desalting on an Empore C18 StageTip and analyzing by LC-MS. Reactions were quenched with 0.5% hydroxylamine and acidified with 2% trifluoroacetic acid, and the 18 samples per plex were then combined in proportions based on the total TMT signal from the check run, to minimize variability in loading between channels. Pooled peptides were desalted on a 50 mg tC18 Sep-Pak (Waters), vacuum-dried and fractionated via high pH reversed phase chromatography, using an Agilent 1200 Series HPLC. Peptides were separated using a gradient of Buffer A (10mM ammonium bicarbonate, 5% acetonitrile) and Buffer B (10mM ammonium bicarbonate, 90% acetonitrile). 6 fractions were collected, which were subsequently collapsed into 3 fractions using a scheme such that fractions 1+4 were combined, fractions 2+5 were combined, and fractions 3+6 were combined. Combined fractions were dried via speedvac, and desalted via c18 StAGE tips. Peptides were then separated on an EASY-nLC 1200 system (Thermo Fisher) using a 40cm, 75uM capillary column packed in-house with Sepax GP-C18 resin (1.8uM, 150Å) with a 120 min linear gradient from 10% to 34% acetonitrile in 0.1% formic acid. Data were acquired on an Orbitrap Eclipse mass spectrometer using a 120 min SPS-MS3 method in data-dependent mode. MS1 spectra were collected at a resolution of 120,000 (350–1400 m/z; AGC target 4e5; maximum injection time 10 ms), with dynamic exclusion for 60 s (±10 ppm). The most intense precursors within a 2 s cycle were selected for CID fragmentation and ion-trap MS2 analysis (NCE 35; isolation window 0.7 Da; AGC target 1e4; maximum injection time 35 ms). Real-time search (RTS)^51^, enabled through the instrument method editor, was used to trigger quantitative scans only for high-confidence peptide identifications. Raw files were converted to mzXML with a modified version of ReAdW.exe. MS/MS spectra were searched with SEQUEST^52^ against a concatenated UniProt human protein database (forward and reverse sequences) containing common contaminants. Search parameters were: fully tryptic peptides with up to two missed cleavages; 50 ppm precursor and 1 Da fragment ion tolerances; variable methionine oxidation (+15.9949 Da); and static carbamidomethylation of cysteine (+57.02146 Da) and modification of lysine and peptide N-termini (+304.207145 Da). Peptide-spectrum matches were filtered by linear discriminant analysis to a 1% peptide-level FDR, then collapsed to a 1% protein-level FDR^53^.

### Proteomics experimental design, plexing, and analysis

We block randomized the CSF samples into 5 tandem mass tags (TMT) plexes for proteomic discovery, keeping the proportion of samples per diagnostic group as constant as possible across plexes while minimizing between-plex differences in age. Intensity for each peptide in each sample was normalized to a bridge sample comprised of a pool CSF from each cohort, included in each plex. 11,579 detected peptides mapped to 1,799 unique gene symbols. The mean normalized intensity (ratio to bridge sample) for each peptide was geometrically averaged across all peptides for a gene symbol to obtain an overall estimated fold change for the gene/protein. Limma^54^ was then used to compare this fold change across specified groups, with the specification model.matrix(∼ group). Results were Bonferroni-corrected for the number of quantified genes.

### Ultrasensitive immunoassay

Protein quantification utilized the ProteinSimple Ella Automated Immunoassay System (Biotechne), performed according to manufacturer instructions using kits designated for human NfL (#SPCKB-PS-002448) and UCHL1 (#SPCKB-NP-016958). CSF was run at a dilution factor of 2 (UCHL1) or 20 (NfL) and plasma was run at a dilution factor of 2. Assay-specific low and high quality controls were prepared per manufacturer instructions using Simple Plex Lyophilized Quality Controls for NfL (#898349) and UCHL1 (#897150) and reconstituted in plate-matched Sample Diluent SD13 (#896098). High controls were diluted from a single concentrate (120 µL in 3,880 µL SD13), and low controls were diluted from the corresponding high control (80 µL in 3,920 µL SD13). Controls were aliquoted for single use and stored at -80 °C. For each plate, fresh QCs were thawed and loaded onto the plate at 50 µL per well.

### Deer mouse PrP endpoint quaking induced conversion (EP-QuIC)

EP-QuIC was run at the Broad Institute according to the protocol specified by Myskiw et al^29^. Deer mouse PrP substrate was a generous gift from the Stephanie Booth laboratory. Recombinant prion protein (rPrP) substrate was thawed and spun through 100 kDa centrifugal filters (Cytiva OD100C33, ≤500 µL per filter) at 14,000 *g* for 10 min at 4 °C prior to use. The master mix was comprised of ultrapure water (Invitrogen, 10977-015), 160 mM NaCl added from a 5 M stock, 1X PBS prepared from powder (Sigma-Aldrich, P3813) reconstituted to a 10X stock, 0.01 mM EDTA (UltraPure 0.5 M EDTA, pH 8.0; Invitrogen, 15575020), 10 µM thioflavin T (ThT; Sigma, T3516-5G), and 0.1 mg/mL rPrP, all given as final concentrations in the 100 µL reaction. The total NaCl concentration per reaction was 298 mM (160 mM added NaCl plus 138 mM from PBS). Note that no SDS was included in the reaction. Master mix (85 µL) was pipetted into each interior well (leaving the perimeter wells unused) of a black, clear-bottom 96-well plate (Thermo Fisher 265300). Neat CSF seed (15 µL, vortexed for 10 s and pipetted up and down 5 times) was added per well and not mixed in. The plate was sealed with MicroAmp Optical Adhesive Film (Applied Biosystems 4311971) using an adhesive seal applicator (Applied Biosystems 4333183), then shaken in an Eppendorf Thermomixer C pre-warmed to, and maintained at, 42°C, at 900 rpm circular shaking for 20 min on a cycle of 90 s shaking, 30 s rest. Fluorescence was read on a BMG FLUOstar Omega with bottom-read fluorescence at 450 nm excitation and 480 nm emission and a gain of 1600, adjusted so baseline fell between 3,000 and 6,000 relative fluorescence units (RFU). Plates were subjected to 1 baseline read and then subsequent reads at 24h, 42h, 48h, and 66h, returning to the Thermomixer C for shaking between each read. Fold increase was calculated as the final RFU divided by the initial RFU per well. A well was called positive at fold increase >4, a sample was called positive if 2/3 or 3/3 replicates were positive, indeterminate if 1/3 replicates were positive, and negative if 0/3 were positive. 4 samples analyzed here had sufficient volume available for only 2 replicates; for these samples, 0/2 was called negative, 1/2 indeterminate, and 2/2 positive.

### Statistics

Data were analyzed using custom R 4.2.0 scripts. Proteomics analysis is described above. Protein abundances determined from Ella assays were compared using Wilcoxon tests, because NfL is not normally distributed. Sensitivity and specificity were assessed using receiver-operator characteristic curves as implemented in the roc function of the R pROC library. EP-QuIC sensitivity was described using Wilson binomial confidence intervals. P values were considered nominally significant at P < 0.05.

### Use of large language models (LLMs)

Claude Code (Sonnet 5.5) was used to refactor, test, and audit human-written source code for this study, as well as to summarize human-written wet lab protocols into methods paragraphs. Claude outputs were subsequently inspected and tested by EVM.

### Data and source code availability

Given the sensitive nature of the patient data, the full raw dataset is available to qualified investigators upon reasonable request with scientific justification and IRB approval. The supplementary data associated with this manuscript contain the source data for all figures and tables herein, including individual biomarker values and diagnostic group for all samples and assays but lacking sex, age, and demographic data. To minimize re-identification risk, the time intervals between longitudinal study visits in these supplementary data and in the figures in this manuscript are exact for converters but are obfuscated for non-converters and controls, in the same manner described previously^13^. These data and the R source code for our analyses are publicly available in the study’s online git repository: https://github.com/vallabhminikel/d178n_biomarkers

## Data Availability

Given the sensitive nature of the patient data, the full raw dataset is available to qualified investigators upon reasonable request with scientific justification and IRB approval. The supplementary data associated with this manuscript contain the source data for all figures and tables herein, including individual biomarker values and diagnostic group for all samples and assays but lacking sex, age, and demographic data. To minimize re-identification risk, the time intervals between longitudinal study visits in these supplementary data and in the figures in this manuscript are exact for converters but are obfuscated for non-converters and controls, in the same manner described previously13. These data and the R source code for our analyses are publicly available in the study's online git repository: https://github.com/vallabhminikel/d178n_biomarkers

## Acknowledgments

This study was supported primarily by the National Institutes of Health (R01 NS132022 to EVM) and by donations to the Prions@Broad fund at the Broad Institute. Biobanking at the National Prion Disease Pathology Surveillance Center was supported by the Centers for Disease Control and Prevention (NU38CK000486 to BSA). Sample collection in the OBSERVE study at Massachusetts General Hospital was supported by the National Institutes of Health (R21 TR003040 to SEA), Prion Alliance, CJD Foundation, and Ionis Pharmaceuticals.

---

**Table S1.** EP-QuIC results at further timepoints and broken down by additional variables.

| **timepoint (hours)** | **group** |  | **positive** | **indeterminate** | **negative** | **total** |
|---|---|---|---|---|---|---|
| 48 | Symptomatic D178N prion disease |  | 14 | 6 | 11 | 31 |
|  | *D178N-129M* |  | *4* | *5* | *11* | *20* |
|  | *D178N-129V* |  | *10* | *1* | *0* | *11* |
|  | Non-prion rapidly progressive dementia (npRPD) |  | 0 | 5 | 14 | 19 |
|  | Asymptomatic D178N carrier* |  | 0 | 5 | 20 | 25 |
|  | Healthy normal volunteer (HNV) |  | 0 | 3 | 10 | 13 |
|  | Positive controls (sCJD & symptomatic E200K) |  | 9 | 1 | 0 | 10 |
| 66 | Symptomatic D178N prion disease |  | 24 | 4 | 3 | 31 |
|  | *D178N-129M* |  | *14* | *3* | *3* | *20* |
|  | *D178N-129V* |  | *10* | *1* | *0* | *11* |
|  | Non-prion rapidly progressive dementia (npRPD) |  | 12 | 6 | 1 | 19 |
|  | Asymptomatic D178N carrier* |  | 17 | 4 | 4 | 25 |
|  | Healthy normal volunteer (HNV) |  | 9 | 3 | 1 | 13 |
|  | Positive controls (sCJD & symptomatic E200K) |  | 9 | 1 | 0 | 10 |
| 42 | Symptomatic D178N by conventional SHaPrP90-230 RT-QuIC result | Negative | 3 | 2 | 7 | 12 |
|  |  | Positive | 1 | 0 | 0 | 1 |
|  |  | not available | 9 | 4 | 5 | 18 |
| 42 | Symptomatic D178N by codon 129 genotype | MM | 4 | 3 | 9 | 16 |
|  |  | MV | 4 | 3 | 3 | 10 |
|  |  | VV | 5 | 0 | 0 | 5 |

**Table S2.** Recombinant dmPrP batch validation by EP-QuIC testing. The batch of dmPrP employed at the Broad Institute to generate data in Table 2 and Table S1 was produced at Public Health Agency of Canada (PHAC). Prior to sending to the Broad Institute, the sensitivity and specificity of this batch was tested by EP-QuIC at a 66 hour timepoint at PHAC. The fact that specificity (0/16 Non CJD samples) and sensitivity (4/4 FFI samples) were seen at 66 hours in these experiments indicates that the spontaneous fibril formation by 66 hours seen at the Broad Institute is not a property of the recombinant PrP batch.

| **group** | **positive** | **indeterminate** | **negative** | **total** | **sensitivity** |
|---|---|---|---|---|---|
| Non CJD | 0 | 0 | 16 | 16 | 0% (0%-19%) |
| Symptomatic FFI | 4 | 0 | 0 | 4 | 100% (51%-100%) |
| Symptomatic GSS | 2 | 0 | 0 | 2 | 100% (34%-100%) |
| Symptomatic E200K | 6 | 0 | 0 | 6 | 100% (61%-100%) |

## Notes

### Competing Interest Statement

The authors have declared no competing interest.

